# Experiences of Parenting with Bipolar Disorder: A Qualitative Study from the Integrated Bipolar Parenting Intervention (IBPI) Trial

**DOI:** 10.64898/2026.12.16.26370077

**Authors:** Eirian Kerry, Fiona Lobban, Neil Caton, Tania Gergel, Ragin John, Monaswee Millward-Brookes, Samantha Russell, Aliya Zaheen, Steven H. Jones

## Abstract

**Objectives:** Parents with bipolar disorder can often experience difficulties that include mood fluctuations and maintaining healthy relationships. Their children may also experience emotional and behavioural difficulties, which are believed to be associated with mood fluctuations in their parents. Parents are often reluctant to seek support, fearing social service involvement, and services do not always recognise the needs of parents with bipolar and their children. We aimed to understand how parents feel and navigate a landscape lacking in tailored support for them and their children.

**Methods:** Semi-structured interviews were conducted with 19 parents with bipolar to understand their experiences of parenting with the condition. Data was analysed using reflexive thematic analysis.

**Results:** Four themes were generated from the data. These included, (i) fluctuating parental involvement; (ii) looking for support; (iii) hidden burdens; and (iv) communicating and understanding. Each theme indicated opportunities and barriers to recovery for parents. Fluctuating moods in parents were perceived as leading to dysregulated emotions in children. Parents indicated a lack of tailored support available, but they were seeking additional help. In the absence of addition help, parents felt a need to hide their difficulties which could become problematic to them. Communication and understanding are key, to enable parents to share their concerns with others without fear of stigma.

**Conclusion:** Parents with bipolar need support and understanding from services, friends and family, including their children. Greater awareness and support are needed for this population to reduce stigma and the impact of self-stigma.

## Introduction

Bipolar disorder (BD) is characterised by extreme fluctuations in mood, which can impact a person’s social functioning^1,2^ including difficulties with establishing healthy relationships^3^. Nevertheless, people with BD are as likely to be parents as the general population^4^ with up to half of the people accessing adult mental health services being parents with BD^5^; they may experience additional difficulties in trying to manage changes in mood whilst parenting^6,7^ which, may in turn, lead to inconsistent parenting styles^8^ and increased household disruption^9^. It is possible, but not yet established, that this could be one causal factor in the elevated levels of emotional and behavioural issues reported in the children of parents with BD^10^ alongside poorer mental health outcomes as they move into adolescence and early adulthood^11^ with higher rates of suicide and BD compared with the general population^12^.

Children may not be told explicitly about parental difficulties in relation to BD^13^ due to fears over how to communicate these^14^; accounts from children suggest that they are able to recognise parental challenges in trying to maintain good mental health^15^ despite this. when Some parents report feeling guilt over the impact they feel their mental health has on their children^13^ with some stating that they are preoccupied with monitoring for early warning signs of BD developing in their children^13,15^.

Fearing involvement of social services is seen as a barrier to addressing difficulties and seeking support^16^ for these parents, with actual separation from children causing significant emotional distress for families^15,17^. Consequently, some parents may try to mask their symptoms^18^. When this is not possible, children report an active role in caregiving,^6^ which can place increased emotional burdens on both parents^18^ and children^15^. Consistent with this, lack of social support for parents with BD is linked with increased risk of maladaptive behaviours in their children as adolescents^19^.

A recent national UK morbidity survey reported a lack of mental health support generally for people with BD^20^. This is even more apparent when looking at tailored support for parents with BD and their children^21^. Maybery and Reupert^16^, concluded in their review that professionals lack the confidence to support both the parent and child, with training needs being seen as a barrier to supporting the wider family^22^.

Clinician reporting of whether service users have children is also variable ^23^. When this is known clinicians see their roles as being more aligned to dealing with possible safeguarding concerns in relation to the child as opposed to child well-being^24^. This gives rise to an underserved, unsupported population of parents and their children.

In response to this lack of tailored support, our team have developed a novel digital intervention aimed at parents with BD (Integrated Bipolar Parenting Intervention; IBPI), to improve both parent and child well-being for parents with a child aged between 4 & 11 years old. In feasibility testing IBPI was found to be acceptable, safe and with signals of benefit for the children in terms of their emotional and behavioural wellbeing outcomes^25,26^. The intervention consists of nine online modules with a focus on normalising experiences of parenting with BD through lived experience narratives and providing mood management and parenting advice to improve mental health, and confidence in parenting. IBPI is currently the subject of a definitive randomised controlled trial testing its clinical and cost effectiveness (NIHR131483l). Further information about the intervention and the study can be found in the co-design and protocol papers respectively^27,28^.

A nested qualitative study was conducted as part of the trial and explored two key issues. The first is reported in this paper and focusses on participants’ experiences of being a parent with BD. We aim to add to the literature by understanding how mothers and fathers with BD feel, navigate and experience a landscape lacking in specialist support for them and their children. The second focusses on participants’ experiences of the IBPI intervention, specifically, and will be reported elsewhere.

## Materials and Methods

### Participants and Recruitment

Parents who had access to the IBPI intervention and who had consented to be contacted to take part in the interviews were eligible for interview. Purposive sampling ensured a diverse sample across variables likely to influence how parenting with BD is experienced: number of previous BD episodes; whether their partner had a mental health difficulty; usage of the intervention, parent gender, age, ethnicity, level of education, employment status, family composition, child gender and age. Participants provided consent to be interviewed by completing a separate consent form prior to the interview commencing.

### Data collection

Individual semi-structured interviews were conducted online using Microsoft Teams^29^ (Version: 26246.1604.5133.838.) with a trained interviewer (SR). Key questions included in the topic guide, relating to experiences of parenting with BD focussed on the following domains:

- Reasons for coming into the study
- Challenges around managing mood
- Challenges around parenting

Interviews were transcribed verbatim by an approved transcriber contracted by the University; they signed a confidentiality agreement before engaging with the work. Transcripts were pseudonymised by the transcriber.

### Data analysis

Data was analysed using reflexive thematic analysis^30^. Interviews were coded by the interviewer (SR) using NVivo software (*Lumivero*, 15.4.0(10))^31^. After familiarising themselves with the data, the interviewer developed initial codes under the concept of “experiences of being a parent with BD.” Initial codes were interpreted by the interviewer who met with the qualitative team (FL, NC) as well as the lead author (EK) regularly to discuss and check initial coding. Codes were developed into initial themes by EK which were shared at a formal analysis day, held with wider members of the research team (AZ, MMB and SJ) to further develop themes. The interviewer collated all feedback which was presented again to the research team. Further iterations of the themes were developed and refined by the patient and public involvement (PPI) advisory group, qualitative lead (FL) and lead author (EK).

### Reflexivity Statement

The research team (including PPI members) were diverse in ethnicity, gender and age with varied and relevant experience of parenting, mental health or BD, all of which are likely to influence data collection and analysis. Specifically, the interviewer, SR, is a parent, qualitative researcher and has family members who are parents with BD. SR shared this information briefly at the start of interviews to foster a sense openness and understanding. This may have enabled more frank conversations from parents, who may have felt more at ease sharing their challenges. SR brought their knowledge and understanding to the analysis, and was more attuned to recognising the positive aspects of parenting with BD.

The lead author (EK) is a parent of two children between 4-11 years old (the target age for the children of the sample), has experience of the general challenges of being a parent, but does not have lived experience of parenting with BD. The research team included an experienced qualitative researcher (FL), BD researcher (SJ), expert by experience of mental health service use (NC) and two research assistants with clinical experience of working with people with a range of mental health difficulties. The PPI group included six people with experience of being parents with BD or having a parent with BD. TG, co-author, has lived experience of parenting with BD and works in partnership with the IBPI study through the national charity, Bipolar UK.

The range of perspectives enriched the analysis and write-up, by challenging implicit assumptions, identifying any “blind spots” in any individual interpretation. And ensuring interpretations were firmly grounded in the data.

## Results

### Participant Characteristics

From the 150 participants allocated to receive IBPI, 70 (46.7%) consented to be contacted for interview. Twenty-five were contacted and selected to broadly reflect the characteristics of the trial population. Most of the sample identified as White British. Half were employed full-time at baseline with a quarter of parents being economically inactive or unemployed. Over half lived with both partner and child(ren) in the home, with a similar figure to this having a male child. Of the 25 invited, 19 parents engaged with the interviews. Four parents did not respond to invitations and two cancelled their interviews without providing a reason. See Table 1 for sample characteristics which demonstrate the diversity in the interview sample’s demographic characteristics.

**Table 1:** Sample Demographic Data^2^.

| **Demographic Information** | **IBPI Full Sample** |  | **Interview Sample** |  |
|  | **N =303** | **%** | **n = 19** | **%** |
|---|---|---|---|---|
| **Parent Characteristics** |  |  |  |  |
| **Age (at baseline)** | Mean 39.75 (range 25-56) |  |  |  |
| **Gender** |  |  |   |  |
| Male | 62 | 20.5 | 5 | 26.3 |
| Female | 238 | 78.5 | 13 | 68.4 |
| Non-binary | 2 | 0.7 | 1 | 5.3 |
| Missing | 1 | 0.3 | 0 | 0 |
| **Ethnicity** |  |  |   |  |
| White  | 269 | 88.8 | 16 | 84.2 |
| Asian  | 11 | 3.6 | 0  | 0  |
| Black  | 5 | 1.7 | 0  | 0  |
| Mixed or multiple group  | 17 | 5.6 | 3 | 15.8 |
| Other  | 1 | 0.3 | 0  | 0  |
| **Employment Status (at baseline)** |  |  |   |  |
| Full-time  | 109 | 36 | 10 | 52.6 |
| Part-time  | 98 | 32.3 | 4  | 21.1 |
| Not in paid employment  | 95 | 31.4 | 5  | 26.3 |
| Missing | 1 | 0.3 | 0 | 0 |
| **Level of Education** |  |  |  |  |
| Primary school or less | 4 | 1.3 | 0 | 0 |
| Some high school | 14 | 4.6 | 1 | 5.3 |
| Completed high school | 31 | 10.2 | 1 | 5.3 |
| Trade/technical college qualification | 61 | 20.1 | 3 | 15.8 |
| University degree | 128 | 42.4 | 8 | 42.1 |
| Post-graduate degree | 65 | 21.5 | 6 | 31.6 |
| Missing | 0 | 0 | 0 | 0 |
| **Child Characteristics** |  |  |  |  |
| **Age (at baseline)** | 4-11 years (median 7 years) |  |  |  |
| **Gender** |  |  |   |  |
| Male | 172 | 56.8 | 13 | 68.4 |
| Female | 129 | 42.6 | 6 | 31.6 |
| Non-binary | 1 | 0.3 | 0 | 0 |
| Missing | 1 | 0.3 | 0 | 0 |

<sup>2</sup> The table includes the demographic data for the sample of parents interviewed, in comparison to the full trial’s sample

Four themes were created to understand participants experiences’ of being a parent with BD, see Figure 1 for a diagrammatical summary. The first theme ‘Fluctuating Parental Involvement’ captures how parents described the ways their mood changes can positively and negatively affect their interactions with their children and how the impacts of these interactions in turn perpetuate further mood fluctuations.

**Figure 1:**
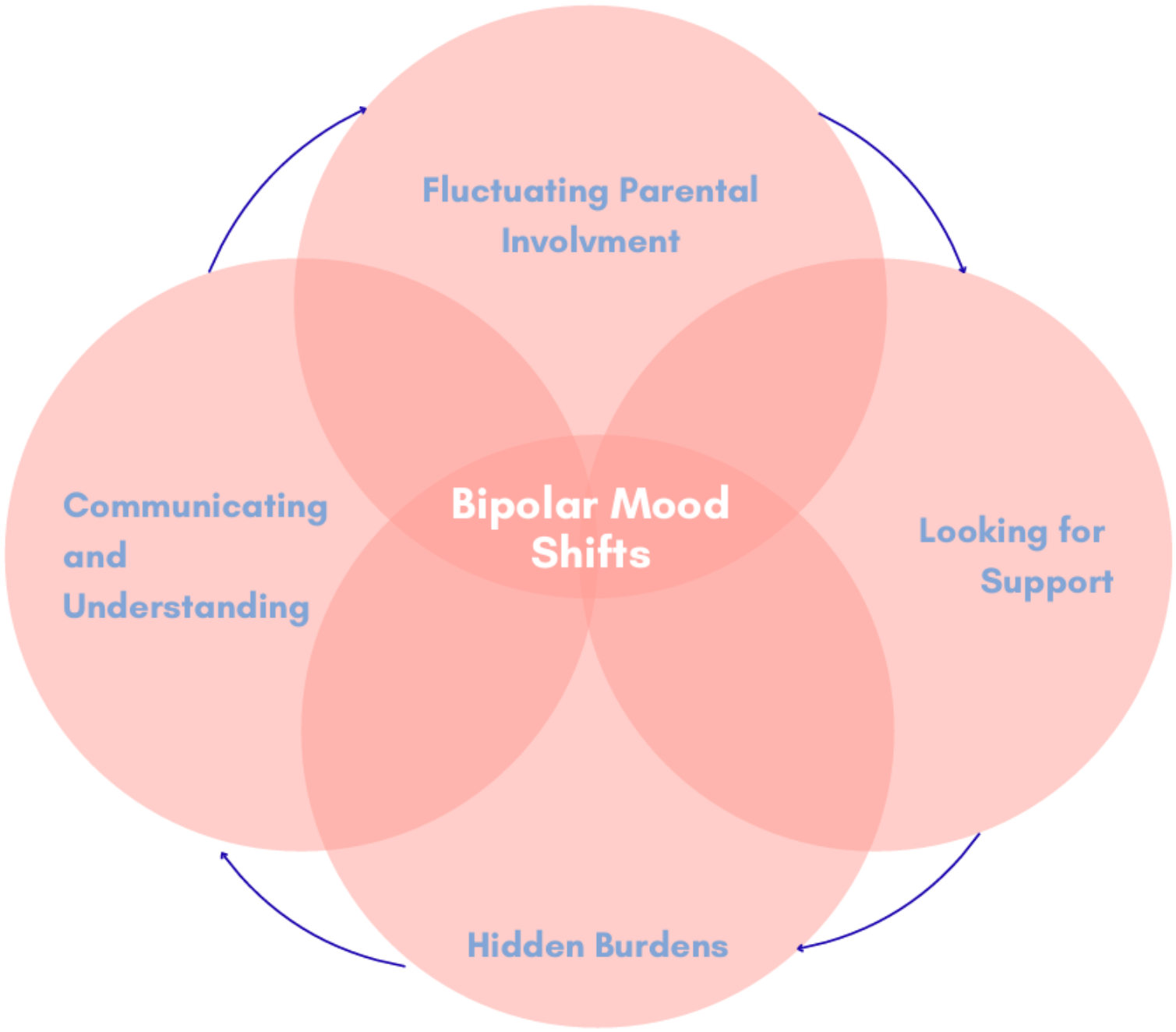
Themes relating to the experiences of parenting with bipolar disorder. Four themes relating to the experiences of parenting with bipolar disorder are reflected in the diagram with each theme leading into and impacting on the next theme with all having an influence and perpetuating shifts in bipolar moods.

Recognition of this vicious cycle drives parents to seek support, (second theme: Looking for Support), but clear gaps in provision can lead to worsening symptoms and can reinforce perceptions of stigma and self-stigma. Within this context parents feel their difficulties are hidden from society and services (third theme: Hidden Burdens), and that there are increasing burdens on their support network (when available), and on themselves, often generating feelings of guilt, isolation and alienation. These feelings can inhibit parents’ ability to communicate their challenges with others, with attempts to hide or downplay the severity of these, leading to a sense of a lack of real understanding from others (theme four: ‘communication and understanding’). Within each theme there are opportunities for change and recovery, however barriers that exist in terms of lack of tailored support, children’s emotional dysregulation, fears over stigma and a lack of understanding from others perpetuate BD mood challenges for parents.

### Theme 1: Fluctuating Parental Involvement

This theme captures how fluctuating mood states can impact parenting styles, with effects on child’s behaviours and the child-parent relationship. Two subthemes emerged (i) benefits of mood shifts and (ii) costs of mood shifts - where both illustrate different aspects of fluctuating moods, the impact on parenting practices and how this then interacts with their child’s behaviours.

Most parents described both positive and negatives of parenting with BD.

#### Benefits of mood shifts

Parents described examples of being highly playful and creative when elevated in mood, sharing how much they generally enjoyed this side of parenting with BD. For some it was seen as a personal strength which enhanced their parenting, facilitating connection with their children and making them feel capable as parents.

> *It’s, it feels fantastic, to be honest. You know, it’s one of those ones where, you think you can undertake any adventure, you could achieve anything, with your kids. And, that feels, you know, as I said, you feel like Super-Dad. So, in that respect, it’s fun, fun, fun. [P02]*

#### Costs of mood shifts

High mood however also came with costs. When parents experienced escalating moods, their children often mirrored this high energy, creating a reciprocal cycle of excitability. This highlighted the difficulty parents faced in maintaining their own mood stability while simultaneously trying to regulate their children’s emotions.

> *…they’re being really buzzy because, bouncing off you. It’s noticing it, and then knowing how to manage that, as well, a little bit more. [P10]*

As mood escalated into manic states parents spoke of having to physically withdraw to maintain safety or deal with feelings of being overwhelmed. Therefore, previous enjoyable high energy, which allowed parents to meet their child’s needs at times became problematic.

Some parents also described how a period of high mood could lead them to dip into low mood. When parents were in low states, some felt feeling unable to interact with their children due to very low energy levels. They also described being emotionally withdrawn and unavailable to meet their children’s demands.

> *So, when I’m in a bad place, I’ll say no to everything. Like, “Can we go to the park?” “No”. [P17]*

The awareness of this absence led to fears and speculation about how this was experienced by their children, and the impacts it might be having on the quality of relationships. Parents described children becoming more challenging as the apparent changes in parent-child interactions were seen as confusing or unsettling to them.

> *I don’t have that kind of close relationship with my children, because, they’ll be like, “I don’t know what else she’s going to say, I don’t know what she’s going to do”. Making them to be scared, which is not ought to be so*. [P01]

These responses from children in turn may feed into the BD cycle of fluctuating moods, with parents experiencing guilt at the perceived impact of their mood instability on their children.

Most parents identified significant challenges. While some challenges were not themselves unique to parents with mood disorders, what became clear was that parenting with BD poses greater difficulties due to the interplay between the child’s moods and the parents’ moods, with the child mirroring parents’ behaviours which can result in more challenging behaviours in children.

> *“And it’s trying to manage myself, as well as my children. It is, ‘cos, you know, we’re all going up and down, up and down. And it’s really quite challenging, you* know?” [P10]

### Theme 2: Looking for Support

This theme captures the limitations of support for parents with BD from mental health services and attempts to address these by finding alternatives. Two subthemes appear in this theme, namely ‘falling through the gaps in services’ and ‘navigating family and friends support.’ There are instances when parents have a good support network in place, however relying on this can trigger feelings of guilt and fear of burdening others.

#### Falling through the gaps in services

There was clear evidence that parents had been looking for support in various formats, not only formal support but also from online resources, forums and community groups, but with little success. Parents identified many sources of information and services, but on the whole, felt they were not relevant to their specific needs. Parenting groups did not capture mental health challenges alongside parenting, and mental health support seemed only available at key points (childbirth) with no provision for longer-term parenting support.

> *“I’ve been to, sort of, some mental health cafes. But, I mean, they are quite generic. So, it’s a nice place to go.... But it doesn’t necessarily give you the same, sort of, sort of feeling of being understood*.*”* [P14]

This was particularly frustrating for fathers with BD, as they already felt excluded from much parenting support because it was felt to be aimed more towards mothers.

> *“But I think dads with bipolar, I think, you know, if you could put them together a bit more. …blokes get left behind a bit in a pregnancy, or a young child thing. They don’t always feel supported. They’ve got, there is a lot to deal with. I know women, the women have a lot to deal with too. But I think particularly bipolar dads*.*” [P17]*

This highlights a key gap in provision and reinforces the assertion that a tailored intervention such as IBPI is warranted.

Despite this, there were instances of a couple of parents managing in spite of the lack of available support:

> *“I don’t really need support or anything because I’ve never had it…So I’ve always been independent. I’ve always been strong and done everything myself. But the process of getting to where I am today has been, you know, its, probably not been the good things*.*” [P20]*

#### Navigating family and friends’ support 

In the context of limited formal support, having supportive others (e.g. partners, wider family, friends) was seen as invaluable. Partners and wider family were generally appreciated for being available and understanding of the challenges experienced by parents, but this support came with a cost. The greater the support described, the more likely parents were to also report feelings of guilt and concern about putting too much pressure on supportive others, fearing that they were burdensome:

> *“…one of the additional worries that I often have is that, particularly when I’m very ill…everything has to be handed over to the other person. And that, that feels difficult doing that*.*”* [P04]

For those with limited available support such as sole parents or parents with unsupportive or in antagonistic relationships there was a sense of navigating the challenges of mental health and parenting experiences alone.

> *“…my relationship with my partner in terms of my mental health is, is very complex …She’s, she’s been at the raw end of everything since I was diagnosed …and she’s kind of retreated from anything mental health related with me. I find that managing my mental health is very much a, a solo activity now*.*” [P19]*

Hence, whatever levels of support were available from friends or family, there was a risk that this could negatively impact parents’ mental health, potentially feeding into BD cycles.

One parent however described having a supportive and understanding relationship where they and their spouse were able to recognise each other’s strengths and limitations. Being in an equal partnership seemed to mitigate against feelings of inadequacy and guilt.

> *“I have now fully been like, “Look, Dad, you do that area. I can’t”. I’m good in other areas, which I can do well and cope with well, but that particular area, no [laugh]…” [P12]*

### Theme 3: Hidden Burdens

This theme explores how parents’ self-awareness of the negative impacts of their mood fluctuations on their parenting can exacerbate feelings of difference and inadequacy, feeding into worsening mood symptoms. The ‘Hidden Burdens’ theme incorporates two subthemes (i) shadows of shame and self-stigma, and (ii) isolation, alienation and stigma. Stigma and self-stigma can create feelings of shame, and fear about seeking support. Within a context of lack of tailored support being offered, parents typically assumed they alone were struggling; these difficulties therefore remained hidden.

#### Shadows of shame and self-stigma

Many parents discussed their idea of an ideal self/parent and described how living with BD symptoms impacted their ability to live up to that ideal.

> *“Mainly just sort of like, me not being happy with myself, in terms of how good a parent I’m being, or you know, like raising my voice more than I should, having low patience, snapping a bit more than I should, all that kind of thing*.*” [P09]*

There was a sense that they were often comparing themselves to other parents without BD, leading to feelings of inadequacy and difference.

Support from others, although welcomed, was compounded with fears of being judged as incapable. Self-stigma in parents was evident resulting in a reluctance to seek help with these difficult feelings increasing the likelihood of a low mood cycle.

#### Isolation, alienation and stigma

Given the gaps in provision, parents assumed that parenting with BD was uncommon and therefore their difficulties were not shared by others and instead reflect their inadequacies and inability to cope. This adds to the sense that their difficulties should remain hidden and unspoken, for fear of a lack of understanding, and being stigmatised by others. Parents described feelings of isolation and alienation as a result.

> *“…other than my Mum, who had bipolar, I don’t know anybody else around me that does. So, even when trying to talk to my friends, they say they understand, but, I don’t think they do, to a certain extent, because they’ve not lived it*.*” [P03]*

As these difficulties are often hidden, parents were unaware of the larger community of parents with BD. This is an important aspect of a tailored intervention like IBPI that is de-stigmatising and can normalise parenting experiences by providing lived experience accounts that are relatable.

> *“I guess, the fact that somebody’s bothering to do this intervention means that it’s obviously a good, you know, like, there’s a good deal of people that are out there that are struggling with this…” [P09]*

### Theme 4: Communication and Understanding

There were a range of examples of parents starting to discuss their mental health challenges with their children to try and help them to understand what was happening.

> *“And then I’ve said, “And there might also be times when I don’t see you as much as I want to, because I get unwell, but I’ll always love you and I’ll always make sure we see each other again as soon as we can”, and all that stuff*.*” [P18]*

What was evident however was how hard it was to talk about BD, with parents being uncertain as to how much to share and what would be appropriate to share.

> *“But I have to admit, I don’t like talking about it with them, because, well, the [youngest], he wouldn’t have a clue. He just doesn’t get it. But our [eldest] I don’t want to worry him, or scare him*.*” [P08]*

Interestingly chronological age was not the main indication of readiness, rather this was determined by the parents’ perception of their child’s level of maturity. Parents seemed to feel able to gauge whether their child would understand the information, how then they would respond to it and whether they could be trusted with the information.

Although these were thoughtful assessments, there was also fear of stigma from others if they learnt their diagnosis and some reluctance to use the term ‘bipolar’ as a result. This is another example of the hiddenness of BD and parenting, discussed in the previous theme:

> *“… how do you talk about, you know, these things, talk about their emotions, talk about yours, in an understandable way? ‘Cos actually, you don’t want to be ill with bipolar*.*”* [P15]

Some parents felt that they had the balance right between sharing and hiding and were reflective on how they had approached conversations about their BD experiences with their children. Even so, this often meant that they were hiding the more extreme nature of their difficulties which they felt might be inappropriate to share given the age of their child. Such attempts to minimise or hide their challenges, could lead to feelings of overwhelm and worsening mood symptoms over time:

> *“I do go out of my way to make sure they’re oblivious, and I genuinely think they are. So, it can result in me, yeah, burning out a bit*.*” [P05]*

## Discussion

This is novel research exploring the experiences of parents with BD in the context of limited tailored services. Four themes were generated from the data (Fluctuating Parental Involvement, Looking for Support, Hidden Burdens and Communication and Understanding), with each theme playing a role in perpetuating cycles of BD mood changes. Parents were aware that their mood symptoms could lead to inconsistencies in their parenting styles, nevertheless they understandably enjoyed the more positive, less extreme experiences of high mood (compared with mania) having energy to be playful with their children. Children however mirrored parents’ excitable behaviours or became challenging when parents were low which could impact parent’s mental health and cause further mood fluctuations. In a landscape of limited support, parents were seeking help and were frustrated at the lack of services tailored to their needs. This led them to rely more on support from friends and family but parents then feared they were burdening others. Parents were aware of the negative impacts their mental health challenges could have on others but often felt alone in their struggles. With no support services tailored to their needs, they believed that they must be alone in finding parenting with BD challenging, exacerbating feelings of inadequacy and shame and resulting in low mood. Fears of being stigmatised by others and their own self-stigma impacted their ability to adequately communicate or share their challenges, so that others (including their children) had limited understanding of their experiences. Instead, parents tended to downplay their experiences which at times led to burnout and an exacerbation of BD symptoms.

These findings support previous research in highlighting the tensions between being a parent and parenting with a severe mental health issue in general, with feelings of inadequacy, alienation and stigma being prevalent^32^. They add a deeper understanding however of the need to recognise parenting with BD as a unique challenge with a need for a holistic approach to supporting this population, offering normalising interventions and opportunities for peer support that are accessible and flexible to fit with the demands of busy family lives. The findings differ to previous research; we did not find evidence of children taking on caring roles^6^. This may be due to the age of the children in our study being 4-11 years old and therefore any support to parents may be less obvious in this age group. In contrast parents were keen for their children to remain unaware to their poor mental health with attempts at hiding their difficulties, increasing risks of parental burnout.

### Implications for Future Research and Practice

Our findings demonstrate that more tailored support is needed to meet a gap in care provision and to help parents with BD to manage mood fluctuations to enable them to parent consistently. More access to tailored support may help to reduce feelings of isolation and alienation in this population. Our findings also suggest that more support may be needed for fathers specifically. Men are less likely to engage with psychological support as services are seen to be targeted more towards women^33^. In our study fathers indicated that currently available parenting programmes did not feel relevant to them. This has implications for future research into current interventions to make efforts to be broader and more inclusive to all parenting roles. This contrasts with Takami Lageborn et al.^12^ who, due to elevated risks to children of mothers with BD, recommend mothers should be the target of additional support for BD rather than fathers.

Barriers to discussing parenting challenges fuel self-stigma and increase the hiddenness of parents’ difficulties. Future interventions should work to help reduce feelings of shame and self-stigma through highlighting both positive and the challenging aspects of parenting with BD, in particular emphasising how parents have been able to navigate their difficulties whilst also meeting the demands of parenting. Yanos et al.^34^ theorised that self-stigma impacts a person’s sense of self and hope in achieving their ideal self; through alternative narratives people can begin to develop a new identity. Our findings suggest that self-stigma interferes with identity as a parent, leading to self-criticism and shame. This has implications for other BD interventions, outside of parenting, that could provide information which offers a more balanced view of the experiences of people with BD. Significant others could then be better informed, especially at the point of diagnosis, where concerns and fears may be more profound.

Overall, parents need support to develop greater skills and confidence to discuss mental health, and the challenges associated with parenting with BD. Our findings are supported by previous research, that parents are concerned about how to talk to their children about mental health^13^. According to Tu et al.^10^ children are able to recognise mental health difficulties in their parents, even without the language to describe it. This supports the idea that parents would benefit from skills training to help them articulate their mental health challenges.

Clinicians working with people with BD may also benefit from training to ask their service users if they are parents, given that reporting of figures is poor^23^. Skills training could help clinicians navigate conversations around parenting with BD that are more comprehensive than solely focused on risk assessment. Mental health training for teachers and schools, with a focus on the specific challenges experienced by parents with BD could also be beneficial. Parents recognised a key strategy for staying well was having time to look after themselves. With more openness within conversations with clinicians and/or educators there may then be opportunities for providing respite to parents and their children (if recognised as young carers).

### Strengths and Limitations

The study generated rich data to develop an understanding of a parent’s experience of parenting with BD in the context of limited support. There was representation in the sample from mothers and fathers which provided unique insights into the different challenges that may be apparent for people in different parenting roles.

The data was analysed by a diverse group of people all with varying experiences of either working clinically in mental health, mental health research, parenting and/or living with BD. A team approach to the analysis provided insights from different perspectives which strengthens the validity of the findings.

We do, however, have more full-time employed parents in the sample. We were limited to sampling from the group allocated to IBPI, randomised from the trial sample, where two thirds of the sample were employed. This may reflect that digital interventions are more suited to people in work with better access to digital devices in comparison to those who are unemployed.

Parents were a self-selecting group who were participants in a trial testing a parenting tool for parents with BD. We may assume therefore that this group of people did not have a breadth of support, were seeking further interventions and therefore shared their experiences in the context of limited support. The literature provides evidence for a lack of support for the many people living with BD^20^ and in particular parents with BD and their children^21^. Despite this, to our knowledge, IBPI is the first integrated BD parenting intervention for this population. Our findings have some transferability to the experiences of other parents with BD, though further work is needed to test these ideas.

We also only interviewed few (15.8%) participants that identified as having mixed ethnicity, with the remainder of the sample identifying as White British. Although this is fairly representative of the UK population, further research is needed to understand more about the experiences of parents with BD from minoritised racial and ethnic backgrounds; it would be important to understand the needs of these communities.

## Conclusion

Parents with BD recognise that their mood fluctuations impact their ability to parent consistently. They have limited support and are seeking greater provision to reduce the burden on themselves and on their support networks. In the absence of tailored support parents described feelings of isolation and alienation. Parents may fear being stigmatised as incapable and therefore seek to hide their challenges, worsening their symptoms. Greater awareness and support are needed for parents to enable better mood management and increase their confidence to parent.

## Supporting information

Supplementary Quotes

## Data Availability

Additional quotes that support the findings of this study are available in the supplementary material of this article. Full transcripts are not publicly available due to privacy and ethical restrictions.

## Acknowledgements

This study was a nested qualitative study, funded as part of the “Clinical and cost effectiveness of an online integrated bipolar parenting intervention: A randomised controlled trial.” The trial was funded by the NIHR Health Technology Assessment programme (NIHR131483).

NHS Research Ethics Committee approval was obtained from West Midlands – Solihull Research Ethics Committee (22/WM/0200). Every participant was required to provide informed consent to take part in the study.

This research was sponsored by Lancaster University Sponsorship Committee.

The views expressed are those of the author(s) and not necessarily those of the NIHR or the Department of Health and Social Care. Neither sponsor nor funder had a role in study design, data collection, analysis or interpretation, report writing or decision to submit for publication.

