## Supplementary Quotes for "Experiences of Parenting with Bipolar Disorder: A Qualitative Study from the Integrated Bipolar Parenting Intervention (IBPI) Trial"

**Supplementary Material: Additional Quotes**

**Theme 1: Fluctuating Parental Involvement**

1. When, when I first went to hospital, she was, she was [a baby]. [P16]
2. I’m quite a, a routine person, and if things aren’t going to the routine I would like them to, then my patience just sort of like goes out the window really, and it affects my mood quite badly.  And with young children, you just can’t be like that [laugh]. So I think, yeah, I think, as much as my mood is relatively stable, I think things, the unexpected, which always happens with children, is always quite difficult for me to manage. [P09]
3. If I was in a low then, I would just, YouTube babysitter, veg on the sofa, not particularly doing activities or things that I should have done with the children.  And then, when I was in a more manic mode, constantly packed with activities, we’d go swimming, we’d go football, we’d go to the park.  And there was no consistency there for the children, at all. [P03]
4. So, when I’m in a bad place, I’ll say no to everything.  Like, “Can we go to the park?”  “No”.  “Can we, can we make bread?”  “No”. “Can we bake a cake?”  “No”.  “Can we watch telly?”  “No, I’m watching something else, you can’t watch what you want to watch”, you know?  “Can we, can we”, I don’t know, “put some music on and dance?” “No”. “Can we go to the cinema”. “No”. [P17]
5. I’m almost on autopilot. So, I’ll do everything, but, and I always say, it’s kind of, “[I'm] home, but the lights aren’t on. She’s kind of just, in the background” …I take a back step almost, from parenting. I kind of let my husband do all that sort of thing. So maybe I’m a bit more detached from the kids. [P07]
6. Like, kids’ emotions affect you, but maybe they affect me greatly… So, like, with bipolar, you can be quite reactive. [P15]
7. So, to me, it can make me really, really tired. It makes me less able to cope with other stresses that might come along. Sometimes it can be that, you know, you might be a bit, I might be a bit more, a bit less patient with the kids, you know, especially if they’re playing up or something. You know, I just, might sort of shout, you know, “Stop doing that”, or whatever. Yeah. And I guess it, it has contributed to a couple of the low episodes that I’ve had recently. [P08]
8. I think at times, I don’t know what it is, but maybe sometimes bipolar makes me more childlike, or more, like, free, and kind of more, imagination and fun. [P15]

**Theme 2: Looking for Support**

1. I was quite proactive in going to my doctor and saying, “I’ve got bipolar.  I’m on medication.  What do I need to do now I want to start trying for a baby?” …I feel like that would have been the point where I would like someone to, not put me off, but to say, in kind of, an honest way, “These are some of the problems that might come up later, and these are some of the ways you can deal with it”. [P18]
2. Literally because I was, I’ve been, I’ve looked for help with bipolar and parenting, more than once. I’ve managed to find, you know, like, women, there’s like, certain women’s, like, Bipolar UK groups, but it’s like, held once a month on a, like, dinner, well, I say dinner time, it’s like, you know, two o’clock in an afternoon. People work. It’s like, there’s never, well, there is nothing. There’s nothing at all. There’s nothing at all, and I think it’s such a, you know, having such a, having any mental health condition and trying to parent is difficult. [P11]
3. … my whole life I've just managed myself and never really got any help or anything. [P20]
4. It’s been a decade of trying to find something to, to help, or even directly address parenting with bipolar. To the point that I actually considered writing a book about it, because I thought, it’s an incredibly niche thing, but, but there’s nothing out there for it, you know? [P19]
5. So, I think there’s very, very little support about, about, well, for parents with bipolar, in particular. I don’t think there’s much support really, for people with bipolar outside of, kind of, mental health services. But also, particularly for parents...I just was looking for any tools, or any kind of, information that would help me on my journey. I feel like, I’ve been quite an unconfident parent... [P18]
6. I just, I, I’m under the mental health team, and I see them quite frequently. And then, like, it’s really quite nice, because it’s, I didn’t realise, being able to talk to somebody, how it offloads a little bit of it. ‘Cos I never used to talk to people. I was very closed and guarded, and then until I had my daughter, and then I found out that, I said, “Right, I want to find out if I’ve got bipolar”. And then, I don’t know, it just, it, I didn’t realise that, it’s like counselling really, I suppose, in some ways. And you don’t realise how offloading, I’ll sit there and I’ll cry with them, I’ll laugh with them. And it’s the reassurance sometimes, that it’s not a family member, it’s a third party, and they’ll explain everything, so that I have an understanding that I’m not maybe a bad parent if I’ve got this, and I’m not. [P10]

**Theme 3: Hidden Burdens**

1. [Daughter] was getting ready for school, and I can’t remember what she lost the plot over, but we were having a lovely morning.  Everybody was getting ready for work and school, and then she lost the plot over, I think it was a pair of socks.  Standard kid thing.  And she lost it.  And I, I didn’t react really badly, but I was having a stern word.  And [partner] came down and defused it by saying, “Come on.  Come and have a cuddle with mummy” and calmed her down.  And I wasn’t in the position to be able to calm her down effectively... [P17]
2. I think, because my two eldest daughters, so, saw me having one episode, one psychotic episode, they saw me.  I think they mark her, mark them for life. [P06]
3. I finished work in July last year. I just couldn’t juggle both, parenting and, yeah, working.  It just wasn’t possible, so I’ve taken a bit of time out for myself, so try and get stable, which I’m not at the moment, but hopefully [laugh], we will get there … I didn’t have the energy levels to work and then be the parent I wanted to be. [P05]
4. Because I think sometimes, particularly when I’ve gone through some of the lows, I’m very hard on myself.  You know, I’m letting them down, I’m not giving this, I’m, there’s not that full attention.  Are they going out, looking a bit dishevelled? [P02]
5. …I think on reflection, I was very very critical of myself, in terms of what any parent can do really, to be honest [laugh]. But that, kind of, overly critical mindset led me to, kind of, ruminate and get very anxious about the way that I was parenting. [P04]

**Theme 4: Communicating and Understanding**

1. So even like, doing the school run and things, at the moment’s a bit of a logistical nightmare.  And that’s partly why [my child] was asking about, “Why can’t you drive?  Why aren’t you at work at the moment?”  You know, “What’s going on?”  So yeah, that’s difficult.  [P08]
2. …you can’t explain to a [young child] you know, “Daddy’s not, like, Daddy’s brain’s a bit in and out, and he doesn’t always, you know, deal with it properly”. [P17]
3. And I’ve only told a select group of people, that I am bipolar.  Basically, people that I trust.  I don’t want the stigma or to be talked about or judged, that I’m not capable of doing things.  You know, there’s just the labels isn’t there, “You’re crazy” … you know, I don’t need to deal with that as well. [P05]
4. But working in the [place of work], I didn’t want the stigma…You know, if you said you had it, you would be, sort of, tarred with it, if you know what I mean. [P10]
5. I didn’t talk with the younger ones, no, but the teenagers, yes.  Sometimes, [Study Child] I explain bits and pieces, but not fully.  I don’t think she’s at the age to fully understand it.  She can understand, like, my physical pains, causing issue, like, “Oh, I can’t run, ‘cos I’m in too much pain.  Or I can’t do that sh”, I can, but it’s a bit harder to explain the mental health side, I’d say. …I think it’s ‘cos it’s, like, traumatic, like, not age-appropriate stuff to talk to a [young child] about [laugh]. ‘Cos you don’t want to be, like, put worry on them as well, like, affect their mental state, by discussing yours and stuff. [P12]
6. No, they’re not aware that I have bipolar yet.  I feel like they’re too young for that. [P09]
7. It’s like parenting, there’s no handbook on how to deal with it.  And it’s quite a difficult one, ‘cos you don’t want to give too much information to a young child, but the same time, they need an understanding.  But it’s not, knowing how to, to tell them, or explain.  It’s a difficult one. ‘Cos you don’t want to explain too much to a too young a child, because that’s, you know, it’s knowing how to approach it. [P10]
